# Integrated genomic and epigenomic profiling of cerebrospinal fluid enables comprehensive liquid biopsy for central nervous system tumors

**DOI:** 10.64898/2026.12.18.26370911

**Authors:** Aditya Deshpande, Camila S. Fang, Kevin Hadi, Alexa Oviedo, Johnathan Rafailov, Eloise Freitag, Saiesha Nooguru, Emma Hanley, Christopher Torres, Athena Stenor, Andrew Ma, Chanel Schroff, Hannah K. Weiss, Neha Dhasmana, Benjamin Miao, Alexandra N. Gewirtz, Eveline Teresa Hidalgo, David H. Harter, John G. Golfinos, Stergios Zacharoulis, Jessica Clymer, Jonathan T. Yang, Jessica D. Schulte, J Ricardo McFaline-Figueroa, Daniel A. Orringer, Marcin Imielinski, Alexandra M. Miller, Matija Snuderl

## Abstract

Molecular characterization of central nervous system (CNS) tumors increasingly requires integrated assessment of mutations, copy-number alterations, structural variants, gene fusions, and DNA methylation, yet serial tissue sampling is often infeasible. Here, we developed NYU COMPASS, a cerebrospinal fluid (CSF) liquid-biopsy workflow that couples TET-assisted pyridine borane (TAPS+) whole-genome sequencing with integrated genomic and epigenomic analysis. The cohort comprised 134 CSF specimens from 113 patients with primary or metastatic CNS tumors. Pre-analytic factors strongly influenced assay informativeness: surgically collected CSF was more frequently blood-contaminated and had lower tumor fractions than lumbar puncture or ventricular-shunt specimens. In paired CSF and tissue specimens with tumor fraction ≥10%, CSF profiling reproduced tissue methylation-family assignments in 78.1% of primary tumors and MGMT promoter methylation status in 93.8%. NYU COMPASS detected diagnostically relevant single-nucleotide variants and indels, copy-number alterations, and gene fusions with recalls of 64.5%, 85.7%, and 69.2%, respectively. Whole-genome analysis additionally resolved complex amplification architectures and structural rearrangements from cfDNA, including chromothripsis, *EGFRvIII*-associated extrachromosomal DNA, *ERBB2* tyfonas, as well as broad and local DNA methylation changes of regulatory elements. Longitudinal CSF profiling detected persistent and evolving tumor-associated alterations and, in individual cases, identified aggressive molecular subclones before their emergence in bulk tissue. Together, these findings establish integrated CSF whole-genome genomic and epigenomic profiling as a comprehensive liquid-biopsy framework for CNS tumor diagnosis, molecular stratification, and longitudinal disease monitoring.

## Introduction

Liquid biopsy has emerged as a minimally invasive approach for molecular profiling, disease monitoring, and therapeutic stratification across oncology (1). In neuro-oncology, its potential is particularly compelling because surgical biopsy may be associated with significant morbidity and may not be feasible for tumors arising in eloquent or surgically inaccessible regions of the central nervous system (CNS). Furthermore, serial CNS tissue sampling is rarely practical, creating a need for biomarkers that enable longitudinal assessment of tumor evolution and treatment response (1–3).

While most liquid biopsy approaches for solid tumors rely on peripheral blood and plasma, the implementation of liquid biopsy for CNS tumors is challenged by the blood-brain barrier, which affects the amount of tumor-derived DNA being shed into the peripheral circulation (4). Consequently, cerebrospinal fluid (CSF) has emerged as the preferred biofluid for CNS liquid biopsy. CSF is enriched for tumor-derived cell-free DNA (cfDNA) and has been shown to more faithfully represent the molecular landscape of CNS tumors than plasma (3, 5–7). Studies using targeted and comprehensive next-generation sequencing have demonstrated the clinical utility of CSF cfDNA for diagnosis, detection of actionable alterations, monitoring treatment response, and tracking tumor evolution in both adult and pediatric CNS tumors (3, 8–11).

Despite these advances, targeted panel-based liquid biopsy approaches remain limited by biological and clinical heterogeneity, inability to comprehensively detect gene fusions, which are diagnostic for multiple types of CNS tumors (32), diverse tumor-specific mutational heterogeneity of primary and metastatic CNS tumors, and the absence of recurrent genomic alterations in some tumors. Despite unique expression and epigenetic signatures, some CNS tumor subtypes still lack recurrent driver mutations, which is even more pronounced in pediatric CNS tumors. DNA methylation based classification has emerged as a pan-CNS tumor diagnostic and prognostic biomarker because it captures lineage- and tumor-specific epigenetic states and forms the basis of modern CNS tumor classification (12–15). Some tumor types for example Diffuse Glioneuronal Tumor with Oligodendroglioma-like Features and Nuclear Clusters (DGONC), High-Grade Astrocytoma with Piloid Features (HGAP), Posterior Fossa Group B (PFB) Ependymoma are currently defined primarily by its distinct genome-wide DNA methylation signature in the WHO Classification (16). DNA methylation is also useful for resolving metastatic Carcinomas of Unknown Primary (CUP) diagnostic dilemmas (17). Recent studies have demonstrated that CSF methylomes can accurately classify malignant brain tumors and recapitulate tissue-derived epigenetic signatures (18, 19). Moreover, the recently developed M-PACT framework showed that methylome-based classification can be achieved from small quantities of CSF cfDNA, accurately identifying diverse CNS tumor types even in samples with low tumor fraction or balanced genomes that are challenging for mutation- or copy-number–based assays (19).

However, most cfDNA methylation assays rely on sodium bisulfite conversion, which degrades DNA, reduces sequence complexity, and limits performance in low-input specimens (20, 21). These limitations are particularly relevant for CSF liquid biopsy, where cfDNA yields are frequently in the picogram-to-low-nanogram range (22). TET-assisted pyridine borane sequencing (TAPS) is a bisulfite-free methylation sequencing technology that preserves DNA integrity while enabling genome-wide methylation profiling at base-pair resolution (23–25). We hypothesized that TAPS+ whole genome sequencing (WGS) would enable detection of DNA methylation signal fand classification rom scarce CSF cfDNA and provide a sensitive platform for noninvasive molecular profiling of CNS tumors. Here, we evaluate the feasibility and diagnostic utility of TAPS-based genome and methylome analysis in CSF-derived cfDNA from patients with CNS tumors and demonstrate its pan-cancer utility across clinical scenarios.

## Results

### Comprehensive Molecular Profiling Assay for Surveillance and Stratification - NYU COMPASS

To address the clinical need for multimodal molecular diagnostics integrating genomic and epigenetic analyses in cfDNA in CNS tumors, we developed a scalable workflow for concurrent genomic and epigenetic profiling and multi-omic analysis (NYU COMPASS, **Figure 1A**). NYU COMPASS profiles cfDNA extracted from CSF with using TAPS+ whole genome sequencing (WGS) and reports (1) molecular tumor fraction (TF) (2) genome-wide methylation classification using DKFZ (Heidelberg) CNS tumor classifier (3) locus specific (e.g. *MGMT*) methylation status (4) genome-wide structural variants (SVs) and copy number alterations (CNAs) and (5) disease-defining DNA alterations, including single nucleotide variations (SNVs), indels, and gene fusions. As such, our assay integrates genomic and epigenomic analysis into a single laboratory and bioinformatic workflow, producing comprehensive molecular information from scant cfDNA input. We next profiled 134 CSF specimens from 113 patients using TAPS WGS at a median coverage of 20.7X (range, 0.44X–63X). Specimens were collected surgically (n = 79, 59%) or by lumbar puncture/ventricular shunt (LP/VS; n = 52, 38.8%), with collection methods information unavailable for 3 specimens (2.2%). The cohort comprised 103 specimens (76.9%) in the primary CNS cohort across 13 diagnostic categories, and 31 specimens (23.1%) in the metastatic/secondary CNS cohort across eight categories. (**Figure 1D**).

**Fig. 1.**
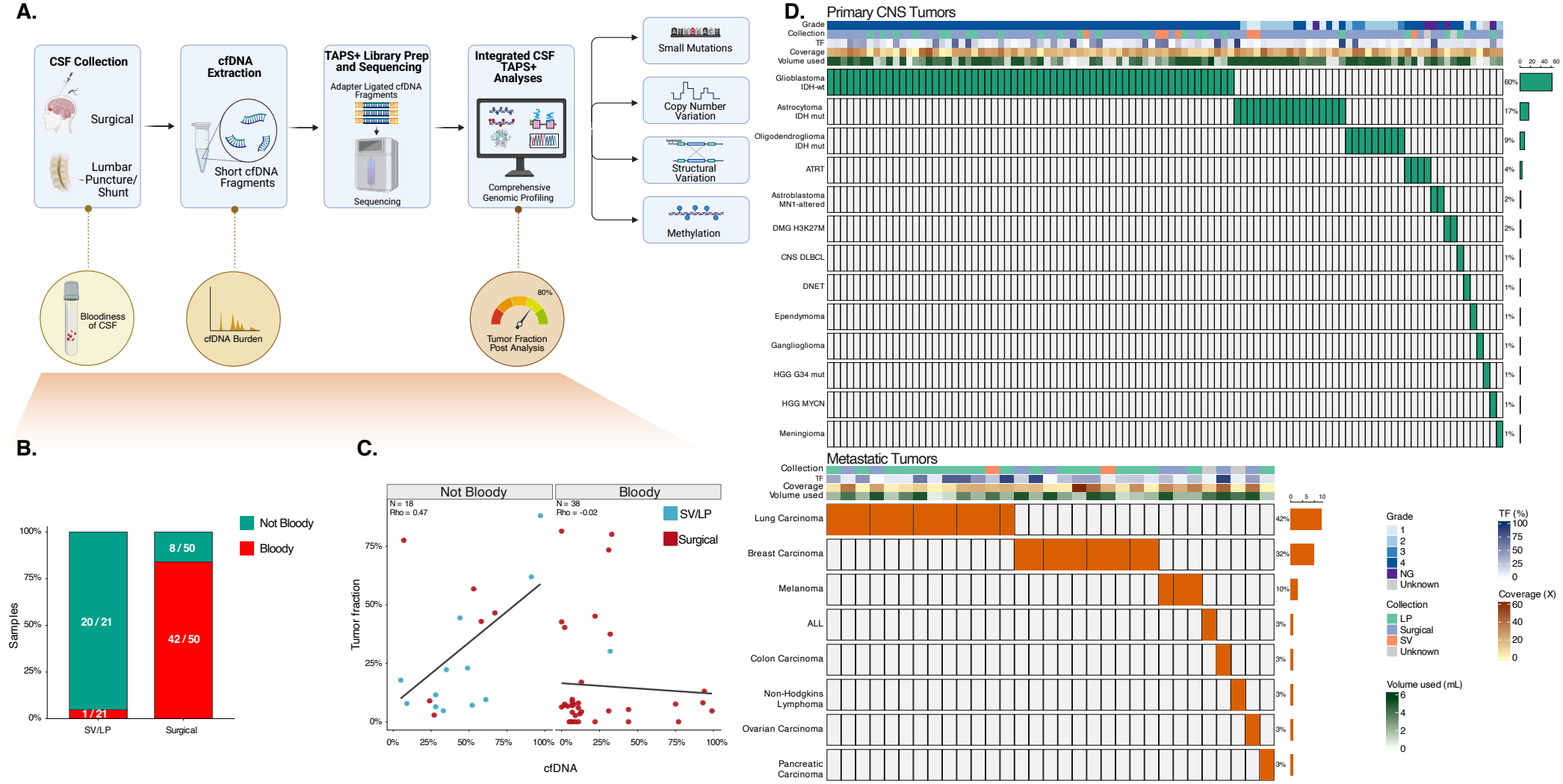
NYU COMPASS study. A: Overview of the TAPS+ based cfDNA liquid biopsy protocol and analysis. B: Visually bloody samples are more frequent in surgically collected CSF samples and C: bloody and surgically collected samples are associated with poor TF. D: Overview of the cohort with clinicopathological, sequencing coverage and TF data. Diffuse gliomas including GBM, astrocytoma and oligodendroglioma represent the majority of primary CNS tumors, while lung and breast carcinoma are most frequent in metastatic cohort.

### Collection method has a major impact on CSF tumor fraction

We first assessed CSF for the presence and fraction of tumor derived DNA using ichorCNA fitting of purity and ploidy to genome-wide TAPS WGS CNA profiles (26). Tumor derived DNA was detectable (ichorCNA TF > 0) in a substantial fraction (116 of 134, 86.6%) of CSF samples. This *de novo* CNA-based assessment of TF in CSF cfDNA correlated with orthogonal tumor-informed analysis of TF as measured by cumulative variant allele fractions (cVAFs) across somatic SNV and indel calls obtained from sequencing of concurrent tissue and matched normal samples (**Supplementary Figure 1C**, see Methods).

Based on previous studies, TF < 10% is considered “low”, and in these samples genome-wide liquid biopsy analyses may have lower mutation detection sensitivity than targeted panel approaches (22, 27, 28). When we compared samples’ collection methods, we found CSF samples collected during the surgery had significantly higher rate of low TF (70%, 56/80 of cases TF <10%) vs. LP / VS cases (38.6%, 22/57; odds ratio 3.67, *P*=0.00024). Investigating pre-analytical factors where data was available, we found that most (42/50, 83.7%) surgical samples were visibly bloody compared with 1/22 (4.5%) LP / VS samples (**Figure 1B**). Blood contamination (Examples shown in **Supplementary Figure 1A and B**) and TF were also reflected in the cfDNA size distribution as shown below. We had 56 samples with complete data from extraction, Bioanalyzer, and TF. In non-bloody CSF (n=18), the proportion of cfDNA fragments (ratio of concentration of cfDNA region between 50bp to 700bp to total DNA concentration) measured by Bioanalyzer correlated with TF (Spearman *ρ*=0.47), implying that DNA fragment size distributions can reliably be used for pre-analytic quality control in visually non-contaminated samples. In contrast, no association was observed in bloody CSF samples (n=38; *ρ*=−0.02), consistent with contamination by leukocyte-derived high-molecular-weight DNA that increased total DNA yield while diluting tumor signal (**Figure 1C**). Taken together we identified gross blood contamination and collection methods as two major preanalytical variables influencing TAPS WGS. Overall, LP/VS samples were less likely to have blood contamination than surgical samples, resulting in a higher rate of informative tumor molecular yield as measured by TF.

### NYU COMPASS accurately detects genome-wide genomic and epigenomic biomarkers from CSF liquid biopsies

CNS tumors require comprehensive work-up including DNA and RNA next-generation sequencing and DNA methylation profiling. We assessed the accuracy and diagnostic value of CSF TAPS WGS across 57 samples spanning the clinical spectrum (42.5%, 37 primary and 20 metastatic tumors, median coverage 22.58X, range 1X-63X, **Figure 2A**) that had at least 10% TF and for which a concurrent solid tumor resection or biopsy sample for which clinical standard-of-care molecular data was available for comparison, including EPIC genome-wide methylation array analyzed using the most recent version of the Heidelberg Epignostix (DKFZ) Classifier (15) which includes *MGMT* promoter analysis (29), comprehensive genomic DNA sequencing panel (NYU Genome PACT, FDA 510(k) K202304), and targeted RNA fusion detection (NYU FusionSEQer) (30, 31).

**Fig. 2.**
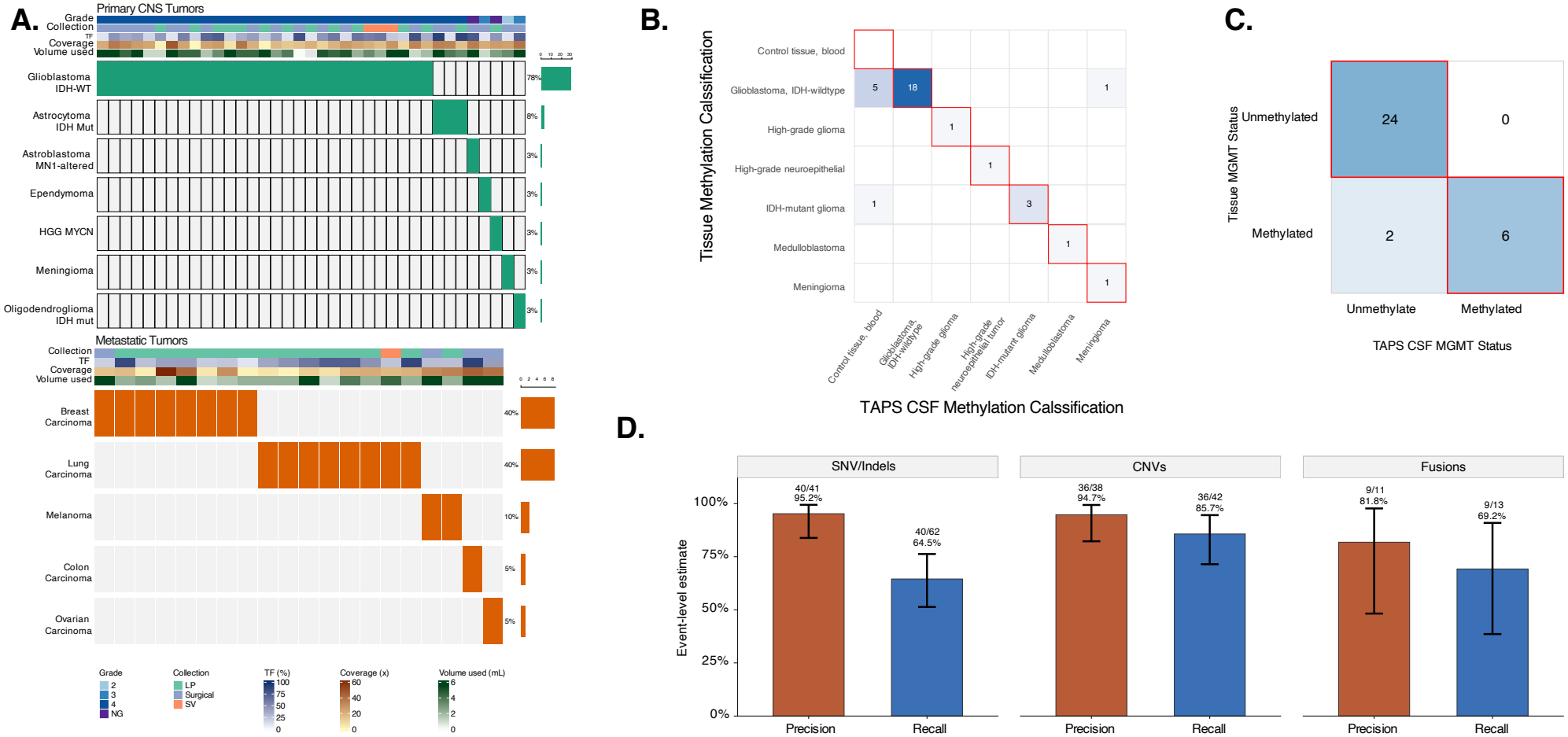
A. Cohort of samples with TF ≥ 10%. B. Comparison of the methylation classifier results from the Tissue (by array) and CSF samples (by TAPS+) shows high level of concordance on the methylation family level, with exception of two samples contaminated by blood and arachnoid cells, respectively. C. TAPS+ based cfDNA MGMT promoter methylation analysis was highly concordant with tissue array-based results. Two false negative cases showed low TF and were contaminated by blood D. Precision-Recall for the various biomarkers compared to standard of care assays for mutations, copy number and gene fusions (NYU Genome PACT and FusionSeqer).

We first evaluated the DNA methylation classification derived from CSF cfDNA in 32/37 primary samples, spanning tumors from 7 histologies and 12 methylation classes that had orthogonal data. Exact methylation-family concordance with EPIC-based classification was observed in 25 of 32 specimens (78.12%). Discordant cases were predominantly lower TF samples (median TF 11%, range 10–22%), which frequently mapped to control brain/blood methylation classes (6 out of 7), consistent with dilution of tumor-derived methylation signals by non-neoplastic DNA (**Figure 2B**). One case classified as meningioma, suggesting contamination with arachnoid cells in the CSF samples. When analyzing GBM samples at the molecular class level classification, there was a variability in GBM subclasses between tissue and CSF based classification which may reflect tumor heterogeneity and different propensity of molecularly distinct GBM subclones to infiltrate CSF (**Supplementary Figure 2A**).

*MGMT* promoter methylation is an essential biomarker to predict response to temozolomide (TMZ) and radiation in high grade gliomas. We next assessed clinically relevant methylation at the *MGMT* promoter (See Methods). NYU COMPASS-derived and methylation array-derived *MGMT* promoter methylation measurements were available for the 32 primary samples. The calls showed strong concordance (93.8%, 30/32; **Figure 2C**). All IDH-mutant gliomas, characterized by a CpG island methylator phenotype, were classified as methylated by both methods. Two samples that were *MGMT* false negative were low TF samples (10.19% and 10.5%) with tumor DNA diluted by *MGMT* unmethylated signal, as reflected by being classified as blood by the methylation classifier. Additionally, as a negative control we assessed the *MGMT* status for all the CSF from the metastatic tumors, with no samples showing hypermethylation. (**Supplementary Figure 2D**). Together, these findings demonstrate that NYU COMPASS-derived methylation profiles support both epigenome-wide tumor diagnostic classification and clinically relevant promoter methylation biomarker assessment.

We then compared driver alterations (12 genes, see Methods) detected by NYU COMPASS with standard-of-care molecular testing. For single-nucleotide variants (SNVs), indels, and copy-number alterations (CNAs), NYU COMPASS results were compared with NYU Genome PACT. Using mutation calling pipeline, followed by manual review of recurrent hotspots, NYU COMPASS accurately detected actionable gene mutations for glioma classification including *TERT* promoter mutation, *IDH1, TP53* and *ATRX* mutations, copy number losses including *CDKN2A/B, PTEN*, and focal amplifications including *EGFR, CDK4* and *MYCN* (**Figure 3A**). Caller only performance can be found in **Supplementary Figure 2D**.

**Fig. 3.**
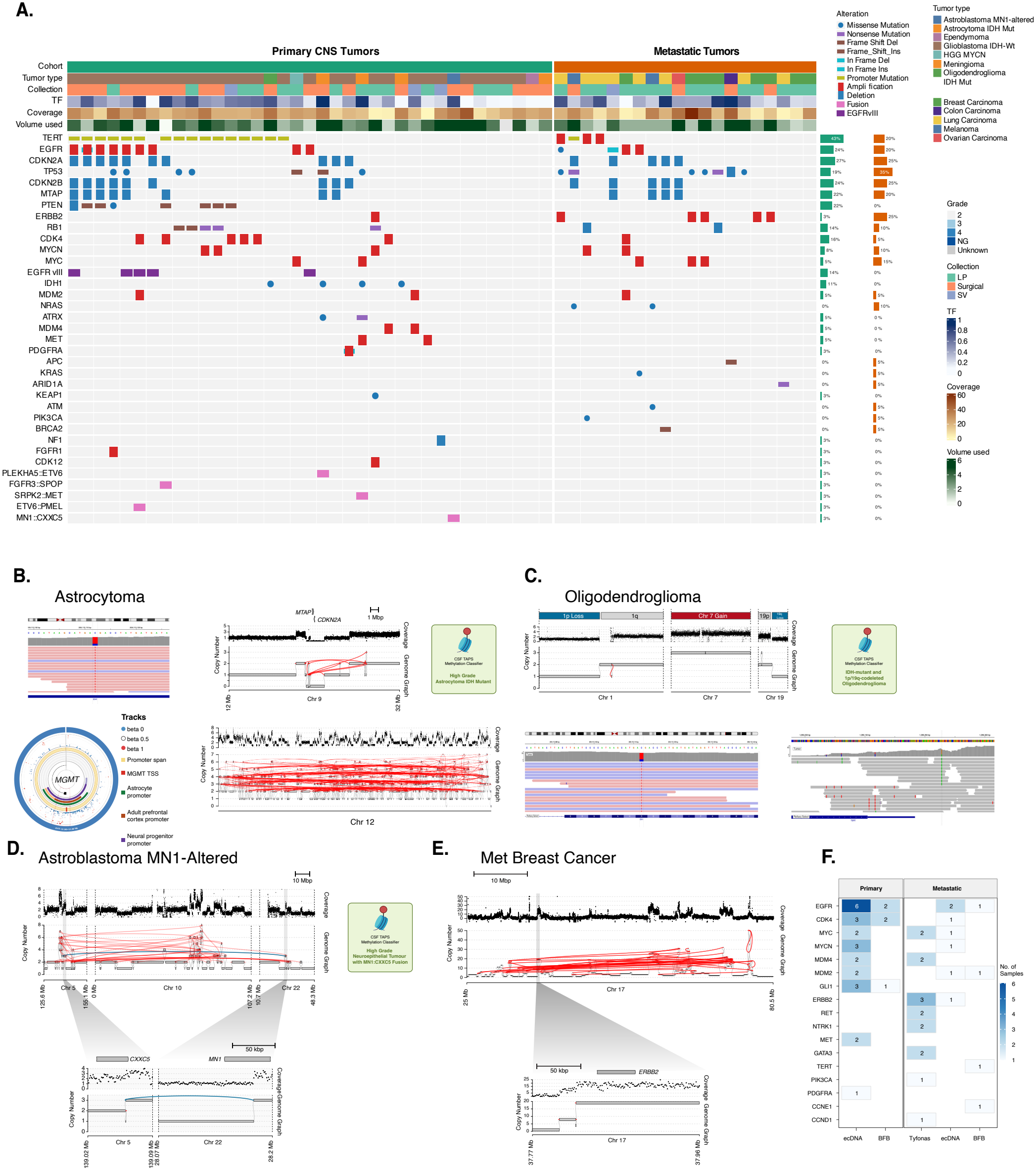
Cohort review: A: Oncoprint with mutational overview of Primary and Metastatic CNS tumors highlighting diagnostic mutations, copy number changes and fusions. Examples of integrated comprehensive genomic and epigenetic diagnostics including B: Astrocytoma, where in addition to pathognomonic mutations, *MGMT* hypermethylation and DNA methylation classification as a high-grade, we identified chromothripsis of chromosome 12, C: Oligodendroglioma with mutational (*IDH1* and *TERT* promoter) and 1p19q chromosomal arm assessment in addition to DNA methylation classification, D: Astroblastoma with disease defining *MN1* fusion, which was a result of a complex structural rearrangement between chromosomes 5, 10 and 22. E: In a case of a metastatic breast carcinoma, *ERBB2* amplification is result of chromosome 17 tyfonas, F. Copy number gains in primary and metastatic CNS tumors are results of distinct complex structural events that can be resolved by COMPASS, including ecDNA, more frequent in primary CNS tumors, or breakage-fusion-bridge cycles and tyfonas, which are frequent in metastasis but not present in primary tumors.

Across a diagnostically relevant 12 genes for CNS tumors, NYU COMPASS achieved a recall of 64.5% (40/62) and precision of 95.2% (40/42) for SNVs and indels. For CNAs, including high-level amplifications (absolute copy number ≥8) and homozygous deletions (copy number = 0) in 10 clinically relevant genes, recall and precision were 85.7% (36/42) and 94.7% (36/38), respectively. Several CNS tumor types are defined by gene fusions (32). Annotated fusion calls from NYU COMPASS SV analysis recovered 69.2% (9/13) of clinically relevant fusions (NYU FusionSEQer) with a precision of 81.8% (9/11, **Figure 2D** and **3A**). Collectively, these results demonstrate that NYU COMPASS enables robust recovery of methylation, sequence, copy-number, and fusion biomarkers from CSF cfDNA for diagnosis and molecular analysis.

### NYU COMPASS non-invasively identifies disease defining molecular features in primary and metastatic CNS tumors

IDH mutant gliomas can be classified in distinct histological and molecular entities with implications for therapy (13). NYU COMPASS provides diagnostic utility through comprehensive non-invasive molecular profiling of CNS tumors (**Figure 3A**) beyond hotspot mutation detection. In CSF obtained from an IDH-mutant astrocytoma, NYU COMPASS identified the canonical *IDH1, ATRX*, and *TP53* mutations, classified the tumor as IDH high-grade by DNA methylation classification, detected homozygous deletions of *CDKN2A/B* and *MTAP*, and revealed chromosome-wide chromothripsis involving chromosome 12. NYU COMPASS also accurately detected *MGMT* promoter hypermethylation (**Figure 3B**). In an IDH-mutant oligodendroglioma, NYU COMPASS identified the defining *TERT* promoter, and *IDH1* mutation together with 1p/19q codeletion and produced a concordant methylation classification (**Figure 3C**).

In a case of a rare neuroepithelial tumor Astroblastoma MN1-altered, NYU COMPASS detected a disease-defining *CXXC5::MN1* fusion but also resolved the underlying complex multi-chromosomal rearrangement responsible for the fusion event (**Figure 3D**).

NYU COMPASS detected copy number aberrations and complex chromosomal changes in metastatic carcinomas **Figure 3A**) For example, in cfDNA sample from a patient metastatic disease and history of breast cancer, NYU COMPASS identified a chromosome 17 *tyfonas* (33) event associated with high-level *ERBB2* amplification (**Figure 3E**).

The high-resolution structural variant and copy-number profiles generated by NYU COMPASS also enabled reconstruction of focal amplification architectures. Among primary CNS tumors, *EGFR* amplification was most frequently associated with extrachromosomal DNA (ecDNA) structures. In metastatic tumors, *ERBB2* amplification was the most common event and occurred across multiple amplification mechanisms, including ecDNA, breakage-fusion-bridge cycles, and *tyfonas* (**Figure 3F**). These complex genomic structural events were previously described in tissue WGS studies but are not currently detectable by existing cfDNA assays (33).

Together, these findings demonstrate that, in high-quality CSF specimens, NYU COMPASS simultaneously captures methylation signatures, sequence variants, copy-number alterations, gene fusions, and complex structural variants, providing a comprehensive molecular characterization of both primary and metastatic CNS tumors from a single CSF sample.

### NYU COMPASS enables longitudinal disease monitoring through serial CSF biopsy

We next investigated how NYU COMPASS could assess CNS tumor evolution across longitudinal CSF samples. In a patient with IDH-wildtype GBM, we had orthogonal data from NYU Genome PACT and NYU FusionSEQer across multiple resection specimens from primary tumor and relapse that allowed us to see the progression of the disease. As is depicted in **Figure 4A**, the first resection for this patient showed *EGFR* amplification without any fusions. As the disease progressed, the *EGFRvIII* fusion was detected in the recurrent tumor, with persistent positive signal detectable in two subsequent CSF samples.

**Fig. 4.**
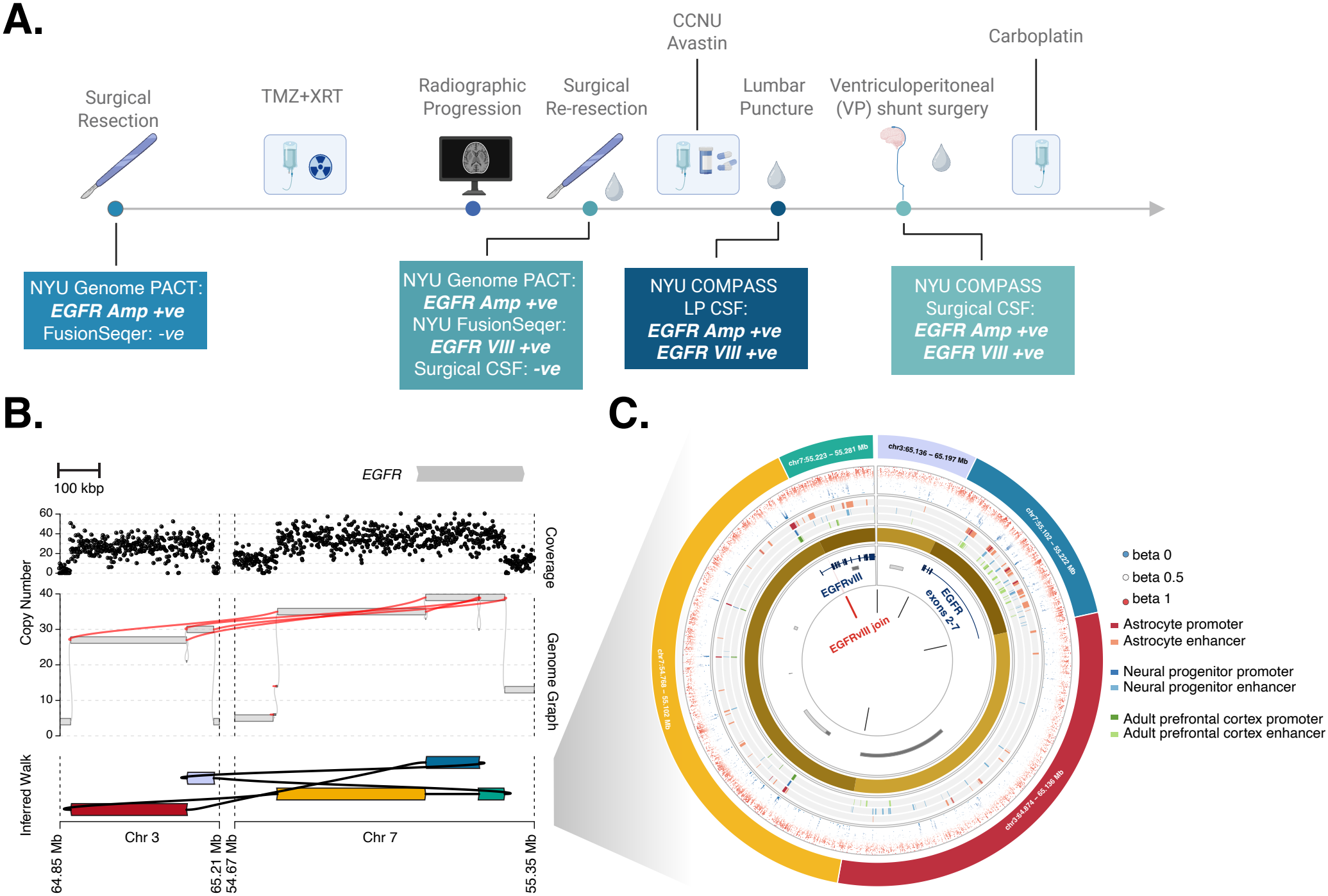
Example of longitudinal cfDNA tracking and tumor evolution. A. *IDH* wild-type GBM patient’s clinical trajectory with molecular findings from the tissue NGS and two CSF samples. Note the evolution from *EGFRvIII* negative to *EGFRvIII* positive CSF sample. B. EGFR amplification structure with rearrangement of chromosomes 7 with chromosome 3, top track shows raw coverage from CSF sample, middle track is a genome graph integrating copy number and structural variations, final track is inferred circular structure of a putative ecDNA affecting *EGFR* C. Molecular anatomy of the ecDNA structure with methylation beta values and the formation of *EGFRvIII* structure enables detailed analysis of DNA methylation status of promoters enhancers engulfed in the ecDNA.

A major advantage of WGS over targeted panels is that it provides a detailed insight into molecular mechanism of structural variants. When we explored the structure of the *EGFRvIII* in this sample, we uncovered a unique mechanism. *EGFRvIII* is believed to be due to a deletion of exons 2-7 within *EGFR* gene (fusion of exon 1 with exon 8). Instead, we found an ecDNA structure that “hijacked” the interspersed exons to part of chromosome 3 leading to the circular structure that comprises this *EGFRvIII* variation (**Figure 4B, C**). This structural variant was consistently present in both CSF samples. Although the two CSF samples were low TF (~6%), given the high amplitude of the *EGFR* event, we were able to infer the complexity of the amplicon from the CSF cfDNA, suggesting that high amplification events can be reconstructed even in low TF samples. Notably, integrated epigenetic profiling also enables detailed view of DNA methylation status of regulatory elements included in the ecDNA structure (**Figure 4C**).

### NYU COMPASS identifies pretreatment CSF GBM heterogeneity and predicts subsequent tumor evolution

Our initial comparisons of DNA methylation classification of CSF and tissue glioblastoma samples identified different GBM molecular subtypes in CSF and tissue in 9/16 initial cases. Previous studies have suggested that most GBMs are composed of coexisting molecular subclones that shift during disease progression (34). Pre-existing phenotypic and genomic evolution in GBM is thought to drive treatment resistance and CSF cfDNA may provide a unique insight in evolution of GBM. As an example, in a patient with IDH-wildtype GBM we analyzed two longitudinal tissue and CSF samples, with COMPASS, which we compared to whole genome sequencing (WGS) and array DNA methylation performed on the tissue samples. While the tissue tumor sample was classified as a GBM RTK1, the CSF sample drawn at the time of surgery classified as GBM PNC (primitive neuroectodermal component) type (**Figure 5A**), a distinct and aggressive GBM subtype (35). NYU COMPASS detected a complex *MYCN* amplification, a feature of GBM-PNC. Notably, this amplification was absent in the WGS of the corresponding tumor tissue. Re-review of the tumor histology identified a minor subpopulation of cells that were less differentiated and exhibited a small round blue cell phenotype often associated with *MYCN* amplifications (**Figure 5, inlay**). Subsequent WGS obtained 6 months later at progression showed full predominance of the relapse tumor specimen by the *MYCN* amplified clone, which classified as GBM PNC on methylation array. The same *MYCN*-amplified, GBM-PNC clone was detected in NYU COMPASS of CSF collected the time of progression. This demonstrates that CSF cfDNA analysis may capture clinically relevant GBM heterogeneity at the time of diagnosis, substantially predating subsequent clonal takeover in aggressive treatment-resistant relapses (**Figure 5**). Given that the diagnostic tissue specimen reflects a localized snapshot of a heterogenous GBM tumor, minor aggressive subclones can be potentially missed in bulk tumor tissue sequencing. The presence of the PNC subclone at the time of diagnosis captured by NYU COMPASS illustrates the synergy between concurrent CSF and tissue analysis.

**Fig. 5.**
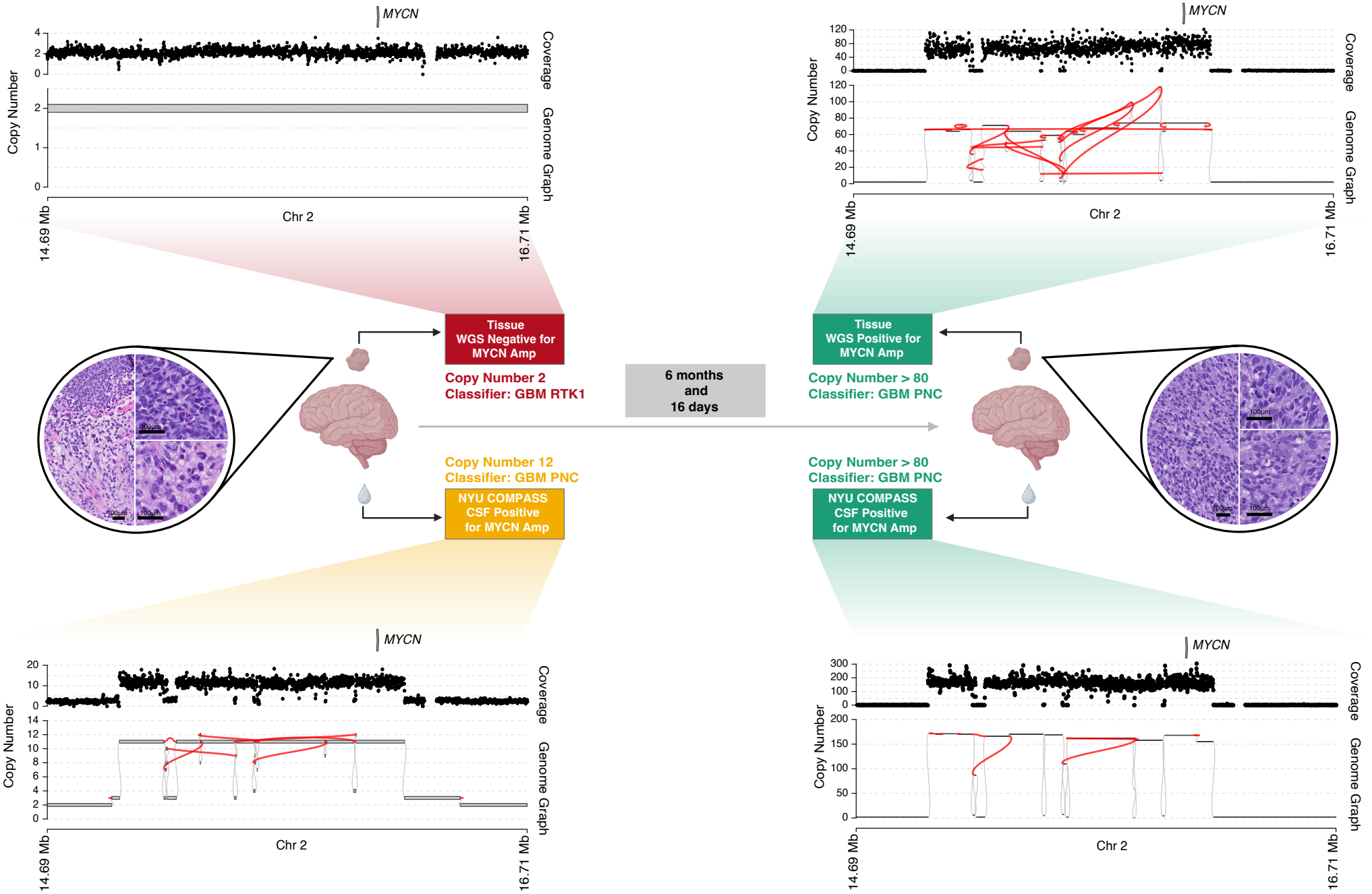
CSF cfDNA analysis captures tumor heterogeneity. Left panels: At the time of diagnosis, tumor classified as GBM RTK1 subtype and showed no CN gains in the *MYCN* locus while the concurrent CSF analysis using TAPS+ showed *MYCN* amplification and classified the sample as GBM PNC, a distinct aggressive subtype of GBM. Interestingly, histology showed a minor subclone composed of primitive looking cells (top upper). Right panels: In a recurrent sample ~6 months later, both tissue sample and concurrent CSF cfDNA sample classified as GBM PNC and showed high-level *MYCN* amplification with complex structural rearrangements. Notably, the recurrent tumor was composed entirely of the small round blue cell component, which is characteristic of *MYCN* amplified tumors. Scale bars 100*µ*m.

### Residual tumor detection in lumbar puncture CSF samples

Disease monitoring of cfDNA from lumbar puncture-derived CSF has been previously shown to enable minimally invasive tracking of disease progression or response to therapy. To explore the potential of NYU COMPASS for longitudinal disease monitoring, we profiled serial LP CSF samples from a patient who following resection of IDH-wildtype GBM showed ambiguous radiology. Methylation classification using NYU COMPASS identified GBM RTK1 on both post-surgical LP-CSFs obtained 18 days and 2 months after surgery (**Figure 6A**). These profiles identified mutational events found on the initial tumor genome PACT profiling, including losses of chromosomes 4, 10, 11, 13 and 22, gains of chromosomes 3, 7, 19, and an amplification of *KIT* and *KDR* on chromosome 4 (**Figure 6A**). Additionally, NYU COMPASS identified ongoing structural genomic evolution around the chromosome 4 gain. Complex structural variants amplifying the *KDR* gene were additionally associated with epigenetic remodeling involving broad hypomethylation of the KDR gene and its surrounding regulatory elements (**Figure 6B**). In contrast, in *PDGFRA* and *CHIC2* locus, hypomethylation was limited to their respective promoters, and *KIT* promoter did not show hypomethylation (**Figure 6B**).

**Fig. 6.**
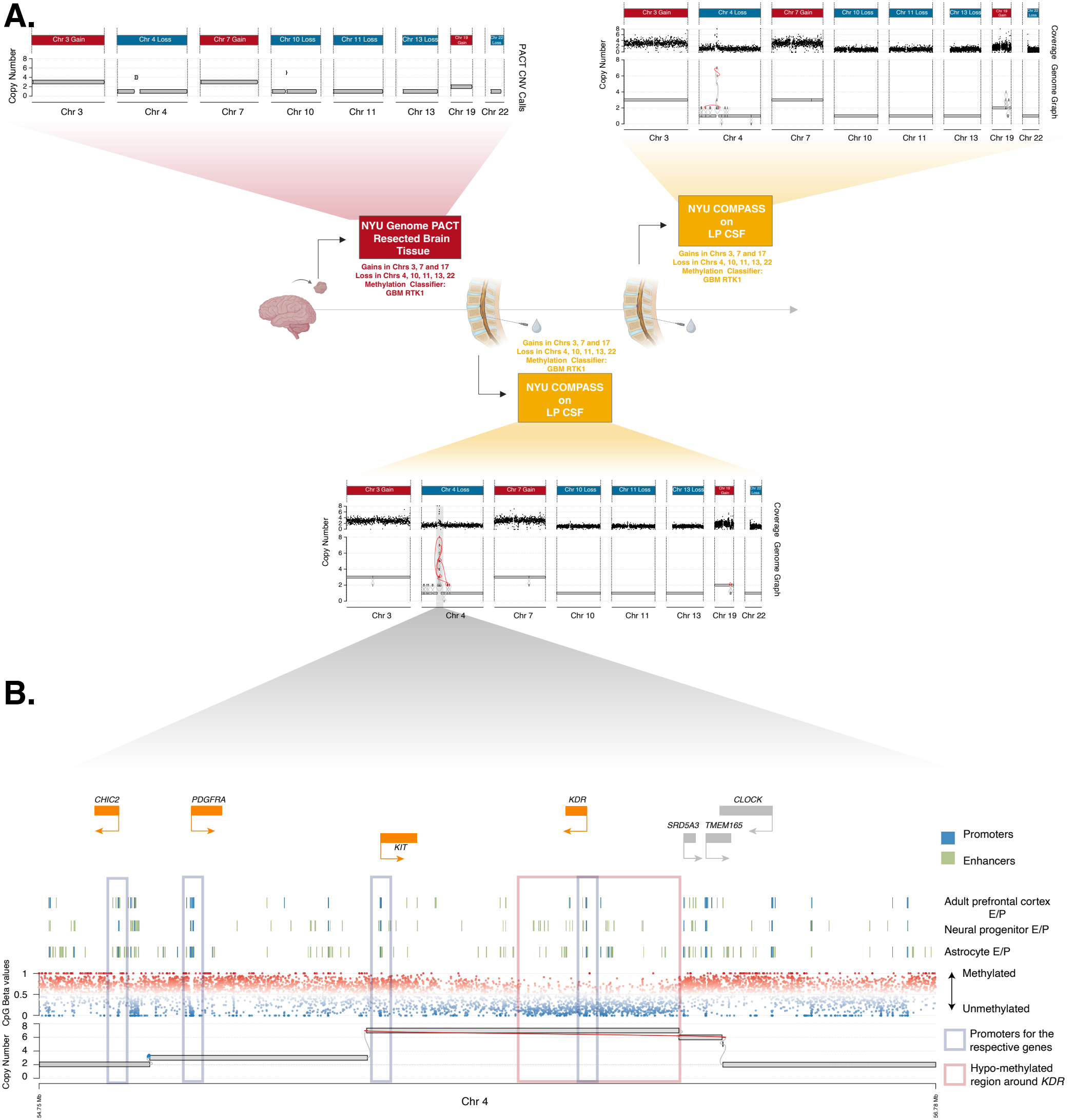
A. Serial samples from tissue and CSF for a IDH1 wild-type GBM patient. First tissue sample is showing the NYU Genome PACT findings with chromosomal level gains and losses. Chr4 shows a gain in the 4q12 region. The subsequent LP CSF cfDNA corroborated the findings indicating persistent tumor after resection, while concurrent imaging was ambiguous. B. Zooming into the epigenetic landscape of the 4q12 gain, we were able to see profound broad hypomethylation in loci containing pertinent enhancers including around KDR gene (highlighted). In contrary, *CHIC2* and *PDGFRA*, located on opposing DNA strands, showed focal hypomethylation limited to their respective promoters.

## Discussion

Our study demonstrates the feasibility of CSF cfDNA profiling workflow using TAPS+ whole genome sequencing. NYU COMPASS enables integrated, genome-wide genomic and epigenomic characterization of CNS tumors from CSF cfDNA, with the potential to complement tissue diagnostics and enable longitudinal assessment of tumor evolution.

Diagnosis of CNS tumors requires the convergence of multiple genomic epigenetic signals, usually obtained by multiple different assays that separately analyze mutations, copy number alterations, gene fusions, and genome-wide and targeted methylation, most commonly on tumor tissue. Through a single CSF cfDNA assay, NYU COMPASS recovers driver mutations, copy number changes and fusions, alongside concordant methylation classifications providing a comprehensive diagnostic workflow.

In most CSF specimens with sufficient tumor fraction (TF), NYU COMPASS profiles recapitulated key diagnostic findings obtained by standard-of-care clinical molecular tumor profiling, including driver DNA alterations, tissue methylation-family assignment, and *MGMT* status. Together, these findings establish a foundation for integrated molecular characterization of CNS tumors with a single CSF cfDNA assay, which can be translated into clinical care for diagnosis and stratification.

Beyond detecting individual drivers, NYU COMPASS enabled sophisticated genome-graph analyses of structural variants allowing individual alterations (e.g. *CXXC5::MN1* fusion, *ERBB2* amplification, *EGFRvIII* ecDNA formation) to be placed in the context of larger complex multi-chromosomal rearrangements currently undetectable by routine targeted sequencing gene panels.

While the clinical significance of these findings is currently unclear, emerging evidence suggests importance for prognosis and management. ecDNA is usually associated with oncogene amplification, adverse prognosis and therapy resistance, as well as its capacity to establish regulatory interactions with other ecDNAs and chromosomal DNA (41). Complex chromosomal rearrangements, chromoanagenesis, including chromothripsis, represent catastrophic forms of genomic instability in which a chromosome or chromosomal region undergoes extensive fragmentation followed by reassembly into a highly rearranged configuration, potentially generating oncogenic fusions and copy-number alterations. While conventional targeted assays can identify fusion products, they lack the ability to detect the complex event and underlying genomic architecture therefore vastly underestimating genomic complexity. Detection of these complex events from CSF cfDNA offers new routes to track CNS tumor genomic and epigenetic evolution through intra- and post-operative sampling with little additional risk to the patient. This will enable future studies to track cancer heterogeneity and the evolution of these complex structural and epigenomic features to clinical outcomes, including therapeutic response in real time.

Our data underscore the need for standardized collection procedures and quality assessments for complete pre-analytical annotation and interpretation of the sequencing results. An important practical observation of our study for clinical implementation is that DNA yield does not necessarily reflect molecular evaluability. Surgical collection was strongly associated with visible blood contamination, and the relationship between fragment-size composition and TF was disrupted in bloody specimens. DNA quantity or size distribution alone may therefore be insufficient for pre-sequencing triage. A visually clean CSF collection without any overt blood contamination is a more accurate prediction of informative tumor derived DNA burden in the pre-analytical assessment and directly translates to corresponding final TF in the post analytical stage. We recommend assessing and recording the bloodiness of the samples before processing and assessing the burden of cfDNA before library prep and sequencing to reduce the rate of samples that yield indeterminate or noninformative results due to blood contamination.

While our observation that samples with 10% TF tend to be sufficient for accurate analysis is consistent with published literature, we have also observed samples with lower TF that provided diagnostic information. Our cohort included a teenager with leptomeningeal dissemination lacking a mass to biopsy, which at presentation was favored to be a diffuse leptomeningeal glioneuronal tumor (DLGNT). However, despite low TF (5%) NYU COMPASS was able to classify the tumor as atypical teratoid rhabdoid tumor (ATRT) MYC subtype, an exceedingly rare entity in this age, with pathognomonic loss of *SMARCB1* gene due to loss of heterozygosity (**Supplementary Figure 3**). These results suggest that improvements to 5-base whole genome analysis with increased read depth may further increase the diagnostic yield of low TF cases providing diagnostic information even if the absence of the complete spectrum of alterations due to synergies between genomic and epigenetic biomarkers.

While CSF liquid biopsy can be used in lieu of tissue diagnostics when surgery is risk prohibitive, the clinical utility of cfDNA CSF analysis at the time of concurrent surgery is currently unclear. Our GBM data suggest that CSF and tissue samples may be dominated by different DNA methylation-defined subclones at the time of diagnosis. This may indicate different propensities of molecular subtypes for leptomeningeal spread and molecular evolution at the time of recurrence. However additional longitudinal data comparing tissue and CSF cfDNA will be required to tease out true heterogeneity and evolution.

While DNA methylation has revolutionized diagnostics of CNS tumors and became integrated into guidelines and clinical management, current protocols rely largely on destructive bisulfite conversion requiring large amount of DNA and resulting in loss of genomic information. Our study demonstrates that by using TAPS+ chemistry, DNA methylation classification and targeted promoter analysis can be performed on small amounts of cfDNA and results integrated with mutational, fusion and copy number analysis into a single comprehensive genomic profiling assay. In addition, we show that whole genome approach provides unprecedented ability to analyze DNA methylation status of regulatory regions involved in genomic events. This provides unique opportunity to study both genomic as well as epigenetic evolution in the CSF space. Furthermore, analysis of regulatory regions may provide clues regarding which genes involved in complex structural variants may be contributing to disease progression.

Broader analytical validation and prospective studies across institutions with standardized sampling and prespecified clinical endpoints will be needed to determine whether the molecular breadth demonstrated here translates into improved disease monitoring and treatment decisions. Furthermore, genome-wide approaches are unlikely to match sensitivity of targeted approaches for low TF samples soon. Therefore, clinical management will likely require a combination of genome-wide and targeted approaches based on specific clinical indications. In summary, we show that integrated genomic and epigenetic analysis of cfDNA is feasible, and provides integrated biomarker analysis that can facilitate diagnostics, enable longitudinal minimally invasive monitoring with real-time readout of tumor biology and its evolution the CSF space. Future studies will delineate its utility in adjuvant and neoadjuvant therapy, radiotherapy and surgical decision making.

## Data Availability

All data produced in the present study are available upon reasonable request to the authors

## Acknowledgments

This research was supported by the Ian’s Friends Foundation and Making Headway Foundation grants (to M.S.). Authors would like to thank Watchmaker Genomics and Brian Kudlow for early access to the TAPS+ chemistry and Aaron Garnett for guidance with experiments, and Heidelberg Epignostix for DNA methylation CNS tumor classifier support.

## Declaration of generative AI and AI-assisted technologies in the manuscript preparation process

During the preparation of this work, the authors used OpenAI Codex (OpenAI) to assist with developing and editing code for data visualization. The authors reviewed the generated code and resulting figures, made revisions as needed, and take full responsibility for the content of the published article.

## Resource availability

This study did not generate new unique reagents, and TAPS+ and sequencing reagents are commercially available. The source code of packages used in these analyses can be accessed at the following links along with dependencies: The samples were processed using the NextFlow framework nf-gos: https://github.com/mskilab-org/nf-gos/; This included the implementation of in-house methods: dryclean: https://github.com/mskilab-org/dryclean; JaBbA: https://github.com/mskilab-org/JaBbA; gGnome: https://github.com/mskilab-org/gGnome R (3.6) was used for developing these tools. Patient genomic data are available for noncommercial purposes from the corresponding author upon Data Transfer Agreement and local IRB approval. Requests for further information and resources should be directed to and will be fulfilled by the lead contact, Matija Snuderl, MD.

## Methods

### Study design and sample collection

All participant samples, data collections, and molecular profiling were performed at NYU Langone Health upon Institutional Review Board approval (IRB protocols: S20-01750, S19-01931, S14-00948, S12-00865). Written consent was obtained from all patients and samples were deidentified following collection. All CSF samples were collected during clinically indicated procedures, whether from the surgical site during resection/biopsy, via lumbar puncture, or from ventricular shunt. Collection time points included at diagnosis, during therapy, or during follow-up depending on clinical availability. All CSF was collected in sterile tubes and refrigerated following collection.

For samples where CNS tumor sample was profiled for clinical care, we retrieved from charts results of the clinically validated NYS DOH approved NYU molecular pathology assays performed an a CLIA certified molecular pathology laboratory. These included: NYU Genome PACT, FDA-cleared matched tumor-normal DNA NGS assay for analysis of mutations and copy number changes, NYU CNS Methylation, array-based CNS classifier of CNS tumor sung Heidelberg Epignostix Classifier, and NYU FusionSEQer, Archer based targeted RNA NGS assay.

### CSF processing, blood-contamination assessment, and pre-analytical QC

Pre-analytical QC was evaluated by integrating CSF collection method, blood-contamination score, Tapestation cfDNA concentration, and ichorCNA-derived tumor fraction (TF). Collection methods were grouped as surgical versus lumbar puncture/ventricular-shunt sampling, and samples with overt blood contamination based on the appearance were classified as bloody. The proportion of bloody specimens was summarized by collection method. Among samples with available cfDNA measurements, the association between cfDNA concentration and TF was assessed separately in bloody and non-bloody specimens using Spearman correlation, with linear fits shown for visualization. To evaluate TF-dependent molecular detection, primary samples with nonambiguous manually curated results were analyzed for three binary endpoints: CNV detection, small-mutation detection, and agreement with the tissue methylation class. TF was used as the continuous predictor in endpoint-specific receiver operating characteristic analyses; areas under the curve were calculated, and operating thresholds were selected by maximizing Youden’s index.

### TAPS+ library preparation and sequencing

CSF was collected intraoperatively or through lumbar puncture and was received and processed by the lab no more than 48 hours after sample collection. Red blood cells were pelleted by centrifugation (600RCF), and supernatant was aliquoted for DNA extraction. CfDNA was manually isolated from 1-4mL of CSF/sample using the Maxwell RSC Rapid Circulating Cell-free DNA (ccfDNA) Isolation Kit and Maxwell Instruments, designed for reproducible recovery of ccfDNA from human plasma and body fluids. Samples were loaded into predispensed reagent cartridges, which included Proteinase K solution as well as a magnetic nanoparticle suspension for DNA binding. The preprogrammed purification procedure was initiated, and DNA was eluted from the nanoparticles for quantification. Total DNA was quantified using High-Sensitivity Qubit fluorometers, followed by running all samples on High Sensitivity cfDNA ScreenTape using the Agilent TapeStation system to determine cfDNA content and fragment sizes.

Library preparation from CSF was performed using the Watchmaker DNA library Prep Kit with TAPS+ chemistry; this chemistry is designed for the detection of 5-methylcytosine (5mC) and 5-hydroxymethylcytosine (5hmC) in the DNA sample and effectively results in the direct conversion of all methylated cytosine (C) to thymine (T). The workflow was split over two days: day one consisted of DNA end repair and A-tailing; this step generates A-tailed, 5’ phosphorylated DNA fragments which are then ligated to T-tailed adapters. This was followed by a post-ligation 0.8X SPRI cleanup. Day two consisted of TET oxidation, converting all methylated Cs to 5-carboxylcytosine (5caC), followed by borane reduction, converting 5caC to dihydrouracil (DHU). This conversion was followed by a 1.8X SPRI cleanup. Libraries were then amplified using PCR; during amplification, DHU is recognized as ‘T’ resulting in final libraries containing T in the place of 5mC and 5hmC bases. After the conclusion of PCR, a final post-amplification 1.0X SPRI cleanup was performed. All samples were then quantified using Broad Range Qubit fluorometers to determine total DNA quantity, and the Agilent TapeStation system was used to visualize final libraries. Samples were run on D1000 High Sensitivity ScreenTape.

Final TAPS-converted libraries were then pooled and submitted for deep sequencing through the NovaSeqX+ sequencing system. Samples were loaded onto a flow cell providing a total output of 32 billion total paired end reads for a projected depth of 500 million reads per sample. Sequenced reads were then demultiplexed, and FASTQ files were provided for subsequent bioinformatic analysis.

### TAPS+ pipeline

The pipeline performs read alignment, duplicate marking, base-quality recalibration and quality control, followed by structural-variant detection with GRIDSS. Single-nucleotide variants and indels were called with Mutect2 in the genomic territory of the 607 genes and TERT promoter region that is targeted by NYU Genome PACT plus 50bp padding. Rastair was used to call SNVs and methylation readout genome wide. Rastair metadata was used to remove methylation readout from Mutect2 calls since all methylated CpGs read as C>T or G>A (**Supplementary Figure 4**). Germline filtering was done based on a panel of normals consisting of calls from 1000 normal genomes and gnomad databases. Coverage profiles were denoised using dryclean (36) and segmented using circular binary segmentation (37). IchorCNA (26) was used to estimate purity and ploidy. JaBbA (33) integrated coverage and rearrangement junctions to infer segment and junction copy numbers in genome graphs. Fusions were called using the gGnome (38) package.

### Methylation signal processing for Classification

CpG methylation was processed from paired strand-specific TAPS modification counts using a negative-binomial generalized linear model. Training used approximately 20,000 CpG sites across 10 TAPS samples with read depth ≥ 10 and high-confidence EPIC array labels: unmethylated (*β* < 0.2) or methylated (*β* > 0.8). For each CpG–sample observation *i* and strand *s*, the modified read count *Y*_*is*_, representing C>T or G>A changes at the respective cytosines of the CpG dyad, was modeled as:

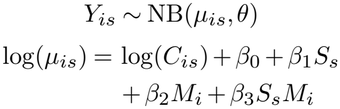

Where *C*_*is*_ denotes strand-specific coverage, *S*_*s*_ encodes strand (0, plus; 1, minus), and *M*_*i*_ denotes the EPIC-derived methylation class (0, unmethylated; 1, methylated). Log-coverage was included as an offset, and the common dispersion parameter theta accommodated variability beyond Poisson sampling. The strand-by-methylation interaction allowed the strand effect on modification rates to differ between methylation classes.

For determining the methylation status per CpG in TAPS samples, the fitted model predicted strand-specific expected counts 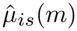 under each candidate state *m* ∈ *{*0, 1*}*. Assuming conditional independence of strand counts given methylation state and coverage, log-likelihoods were summed within each CpG pair:

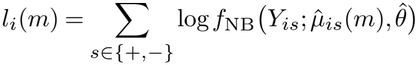

where *f*_NB_ is the negative-binomial probability mass function. With fitted parameters treated as fixed and equal prior probabilities assigned to the two classes, the methylated-class probability was calculated as:

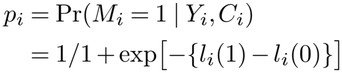

CpGs were classified as methylated when *p*_*i*_ ≥ 0.5, where 0.5 is the classification threshold. These probabilities per CpG were used as inputs for the classifier after downsampling to CpGs overlapping the EPIC array.

### *MGMT* promoter methylation determination

*MGMT* promoter methylation probability was estimated from the mean TAPS-derived M-score across a 762-bp *MGMT* CpG island at chr10:131,264,949–131,265,710 (hg19; annotatr island:13628). This interval contains the two *MGMT*-STP27 probe sites, cg12434587 at chr10:131,265,209 and cg12981137 at chr10:131,265,575. A bias-reduced Firth logistic regression model was trained in primary samples with tumor fraction ≥ 20% and known tissue *MGMT* status, using tissue methylated versus unmethylated status as the binary outcome and the standardized mean CpG-island M-score as the predictor. The fitted model converted each sample’s M-score into a methylation probability between 0 and 1; probabilities ≥ 0.5 were classified as methylated and probabilities < 0.5 as unmethylated.

### PACT-targeted CSF variant allele fraction versus ichorCNA tumor fraction

We assessed the association between PACT-targeted CSF variant allele fraction (cVAF) and tumor fraction (TF) estimated by ichorCNA in the primary tumor cohort. Samples were included if they had an available ichorCNA TF estimate, mean sequencing coverage ≥ 10×, and informative sequencing counts at one or more matched tissue-defined targets. Targets comprised variants reported by PACT in the matched tumor specimen across all genes, retaining entries with a passing or unspecified bioinformatics QC filter. Duplicate targets were removed, and variants were matched to CSF sequencing records by chromosome, position, reference allele, and alternate allele after minimal allele normalization. Equivalent indel representations were resolved by comparing their resulting alternate haplotypes against the GRCh37 reference. For targets other than C>T or G>A substitutions at reference CpG sites, alternate-allele counts and total informative depth were extracted from the raw Mutect2 AD field. The numerator comprised counts supporting the tissue-defined alternate allele, and the denominator comprised the sum of reference and all alternate-allele counts. When the target allele was absent from the raw Mutect2 VCF, valid allele-specific counts from the corresponding raw rastair record were used when available. Counts from different callers were not combined at the same target. For multiple tissue-defined alternate alleles represented in a single VCF record, alternate counts were summed and the shared denominator was counted once. To limit inflation of cVAF by TAPS-mediated cytosine conversion, C>T and G>A substitutions at reference CpG sites were quantified using strand-specific counts from rastair v2.1.0.. Records with ambiguous CpG context or invalid counts were excluded. Covered CpG records were evaluated even when rastair did not emit an alternate allele (ALT=.), allowing sites with positive informative depth and zero alternate observations to contribute measured zeros.

One pooled, coverage-weighted cVAF was calculated per sample:

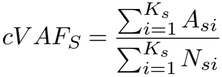

Where *K*_*s*_ is the number of evaluable target loci in sample *s, A*_*si*_ is the number of observations supporting the tissue-defined alternate allele, and *N*_*si*_ is the corresponding informative depth. Numerator and denominator counts at each locus used the same caller and strand-selection rules. Loci lacking usable counts or informative depth were treated as missing. Samples with positive pooled informative depth but no alternate observations were assigned cVAF = 0 and retained. Beyond requiring positive informative depth, no additional target-level depth threshold was imposed.

The association between cVAF and ichorCNA TF was evaluated across the 57 evaluable samples using Spearman’s rank correlation, with a two-sided approximate P value to accommodate tied ranks. An unweighted ordinary least-squares regression with an intercept was displayed as a visual summary. cVAF was compared directly with ichorCNA TF without adjustment for mutation clonality or locus-specific copy number.

### Small mutations analysis and PACT comparison

SNV/indel precision and recall were evaluated in eligible primary samples with both a TAPS mutation file and a matched NYU Genome PACT record. Analysis was restricted to the prespecified CNS mutation gene set and passing SNVs/insertions/deletions. The full list of genes: *TP53, IDH1, IDH2, FUBP1, ATRX, CIC, RB1, PTEN, NF1, EGFR, TERT, FGFR1*. Events were matched within each sample and gene using normalized protein-level, coding-level, or genomic-coordinate /REF /ALT representations. Recall was calculated as the proportion of PACT-positive events detected by TAPS, whereas precision was the proportion of TAPS-positive events also identified by PACT. Discordant calls were manually reviewed in the TAPS BAMs: false negative calls that were present in the BAM were rescued for recall, TAPS false positive calls with evidence in the BAMS were rescued and excluded from the precision calculations. These events represented private events in the TAPS samples that may have risen from heterogeneity or clonal evolution. Exact binomial confidence intervals were calculated for both metrics.

### Copy-number analysis and NYU Genome PACT comparison

CNV precision and recall were evaluated in eligible primary samples using reported PACT tissue CNVs as the reference standard. Amplifications and deletions were normalized and matched between TAPS and the reference by sample, gene, and alteration type. Heterozygous deletions with copy number 1 were excluded. Amplifications in *EGFR, CDK4, ERBB2, MYCN, MYC, MDM2, MDM4, MET* and homozygous deletions in *CDKN2A, CDKN2B* and *RB1* genes were considered. Recall was defined as the proportion of reported CNV events detected by TAPS, and precision as the proportion of TAPS CNV calls present in the reported reference set. Discordant events were manually reviewed and reclassified when evidence supported the event in the initially negative assay; false-positive events lacking an interpretable manual review were excluded from the manual precision denominator. Exact binomial confidence intervals were calculated for both metrics.

### Fusion and structural-variant analysis and NYU FusionSeqer comparison

Fusion performance was evaluated in samples with a positive FusionSeqer reference result and restricted to the predefined genes: *ALK, BCOR, BRAF, COL1A1, CSF1, EGFR, ERG, ETV6, EWSR1, FGFR1, FGFR3, FN1, KIAA1549, KIF5B, MAML2, MET, MYB, NAB2, NCOA2, NFIB, NR4A3, NTRK1, NTRK3, PDGFB, PLAG1, RET, ROS1, SS18, SSX4, STAT6, TACC3, TERT, TFE3, TMPRSS2, TRPS1, USP6, ZC3H7B*. FusionSeqer events and TAPS calls were normalized to gene-pair labels and matched within each sample using an order-independent key. EGFRvIII was handled separately as an EGFR intragenic exon 1–8 event. Recall was the proportion of targeted FusionSeqer events recovered by TAPS, while precision was the proportion of targeted TAPS fusion calls that matched FusionSeqer; FusionSeqer-negative and unavailable samples were excluded from both denominators. Exact binomial confidence intervals were calculated. gGnome represents DNA structural variants as a genome graph, typically using junctions inferred by JaBbA. A putative gene fusion is annotated when a rearrangement junction connects intervals overlapping two genes in an orientation compatible with joining those gene partners; intragenic rearrangements such as the EGFR deletion producing EGFRvIII can also be recognized. Thus, these are DNA-based structural-fusion predictions and do not independently demonstrate transcription or expression of the resulting fusion.

### Whole genome sequencing (WGS)

WGS was performed using residual tumor and matched normal DNA remaining after clinical Genome PACT testing. DNA extracted from formalin-fixed, paraffin-embedded (FFPE) tumor tissue underwent a base excision repair (BER) procedure before library preparation. Sequencing libraries were prepared using an FFPE-compatible library preparation kit from Watchmaker Genomics according to the manufacturer’s instructions. Libraries were sequenced on an Illumina NovaSeq X instrument to a target coverage of 150× for tumor samples and 50× for matched normal samples.

WGS analysis was performed using nextflow 26.10.6.15032 with pipeline nf-gOS in which processing steps from alignment, QC, and variant calling were performed. Briefly, within this nextflow pipeline, fastqs were aligned to GRCh37 using Parabricks fq2bam 4.7.0-1, which runs the equivalent bwa mem (v0.7.15) and GATK4 duplicate marking, and base quality score recalibration, and QC analysis computing alignment statistics, insert sizes, and total coverage. Regions of poor alignment and mappability defined in a GRCh37 specific blacklist as described previously (40) were removed for coverage and copy number analysis. For copy number calling, binned raw read depths were computed across 1 kbp windows and were denoised using Dryclean (36) to remove coverage biases using a Illumina coverage panel of normals generated across 400 generated whole genome coverage profiles from TCGA. Initial segmentation was then derived from windowed coverages using denoised coverage profiles using Circular Binary Segmentation (37). Structural variants were called using GRIDSS version 2.13.2 (39) with default settings. As described previously (33), genome graphs were generated using JaBbA using CBS segmentation, binned denoised coverage, and structural variants to derive both segments and rearrangements fit to integer copy states genome-wide. Complex amplifications including ecDNA were called using previously described algorithms available in R package “gGnome” applied to JaBbA graphs. Mutation calling was performed using HMF Sage (v4.2)

### Chromatin state annotation and regulatory track visualization

Chromatin-state annotations were downloaded from the Roadmap Epigenomics data portal as BED files from the 15-state core-marks ChromHMM model in the hg19 reference assembly. We used reference epigenomes for astrocytes (E125), neural progenitor cells (E007), and adult prefrontal cortex (E073) to generate the regulatory annotation tracks in Figure 6. For visualization, states 1_TssA, 2_TssAFlnk, and 10_TssBiv were grouped as promoter-associated, and states 6_EnhG, 7_Enh, 11_BivFlnk, and 12_EnhBiv were grouped as enhancer-associated. Adjacent intervals belonging to the same reference epigenome and regulatory class were merged before plotting.

---

**Fig. S1.**
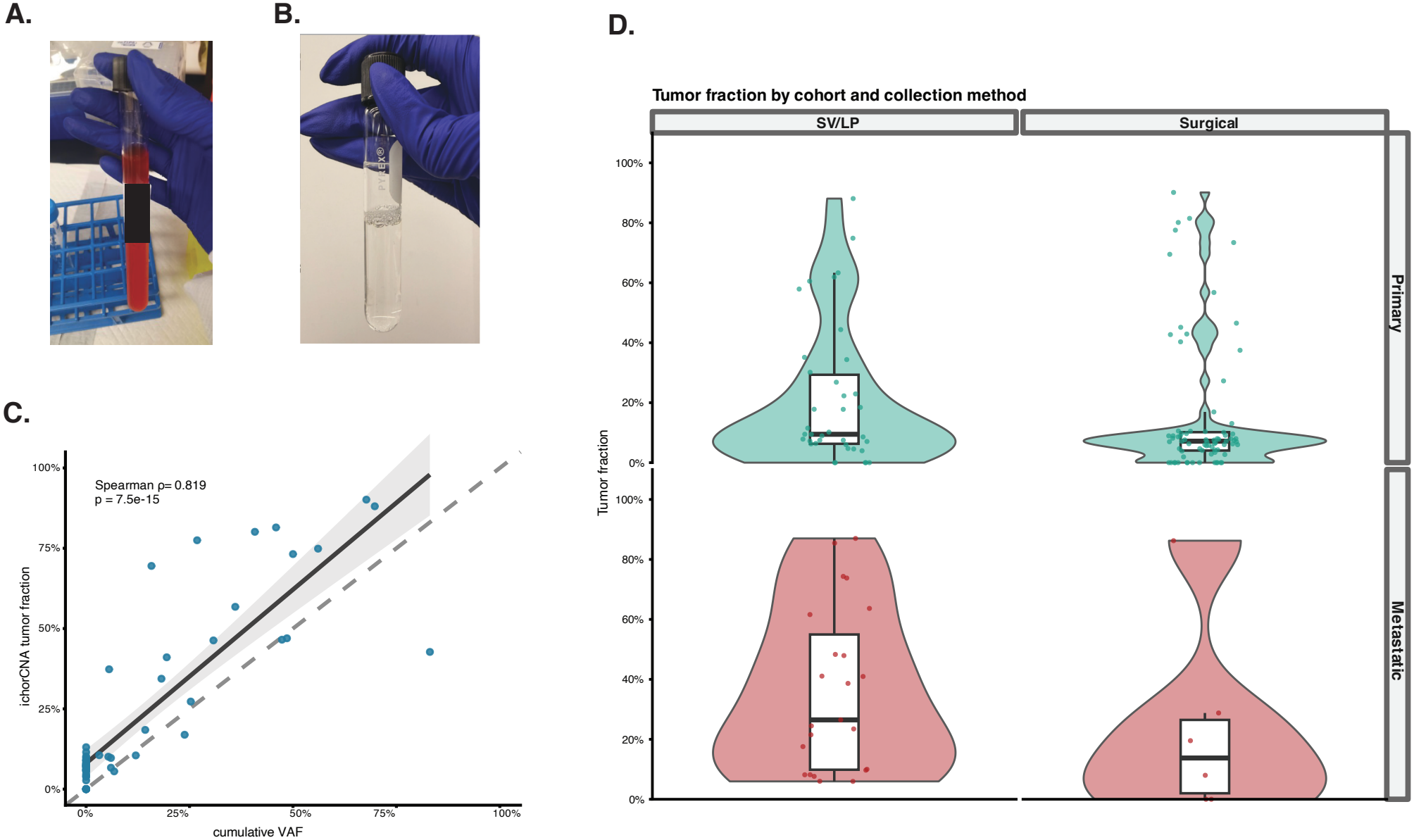
A. An example of a bloody CSF sample collected during the surgery. B. An example of clear CSF. C. Correlation between IchorCNA TF estimation and cumulative VAFs. This confirms the robustness of the TF estimates we are getting that are used in subsequent analyses. D. Distribution of TF across the primary and metastatic cohorts faceted by method of collection. Generally, most of the low TF samples (< 10%) were primary tumors collected during the surgical resection. Metastatic samples showed higher TF burden as is expected.

**Fig. S2.**
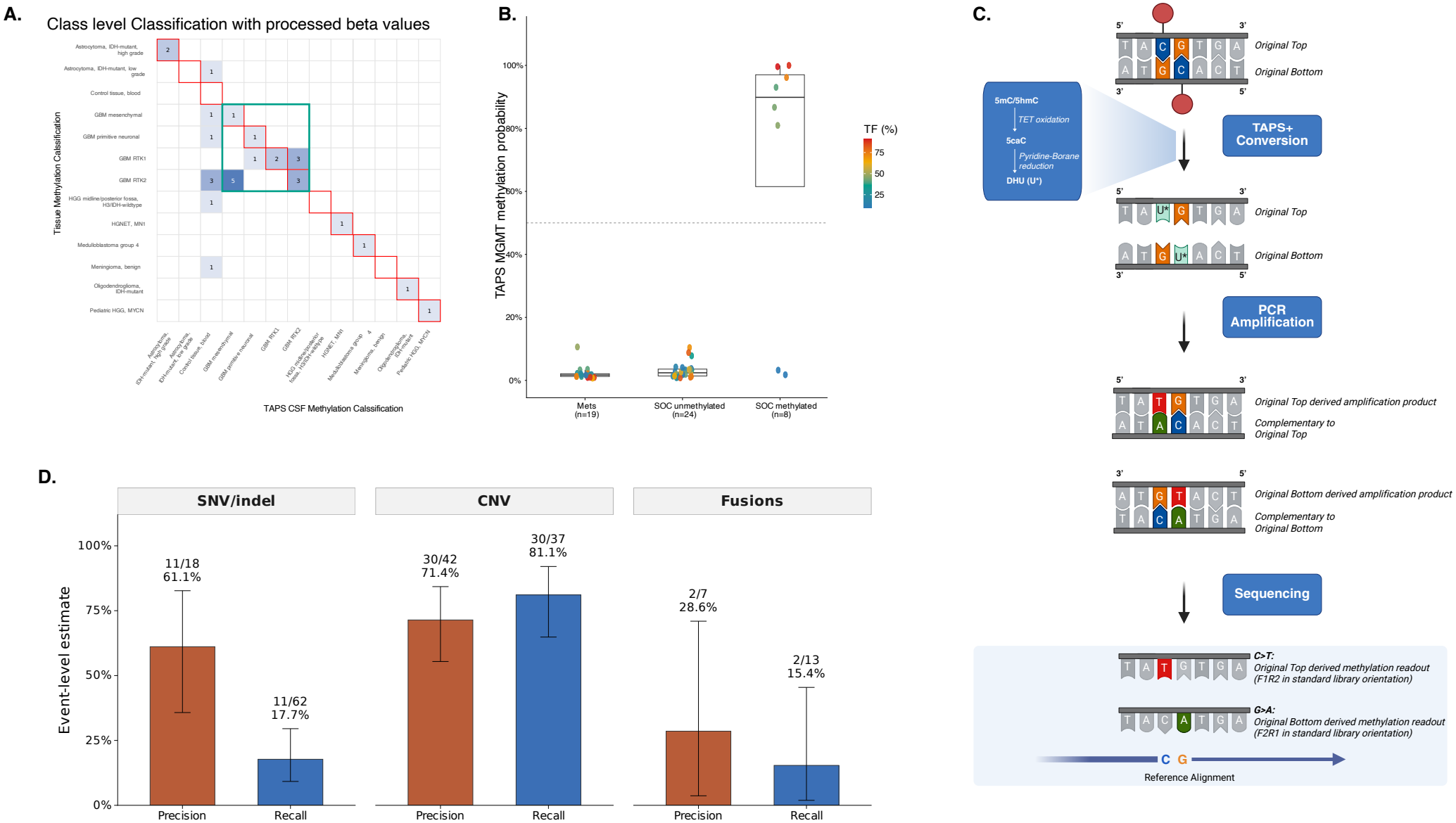
A. Class level confusion matrix using beta values after using the linear model. The green square encompasses all the GBM subtypes. Sample presented in Figure 4 is one of the discordant sample within the GBM subtypes. These discordants in some samples reflect tumoral heterogeneity. B. TAPS CSF MGMT results. Metastatic CSF samples are used as negative controls. The two samples that are false negative have very low TF further demonstrating the importance of TF in single locus methylation calls. C. Schematic of the methylation signal read as a C.T/G>T conversion in TAPS+ libraries. D. Caller-only performance of the various biomarkers without any annual curation.

**Fig. S3.**
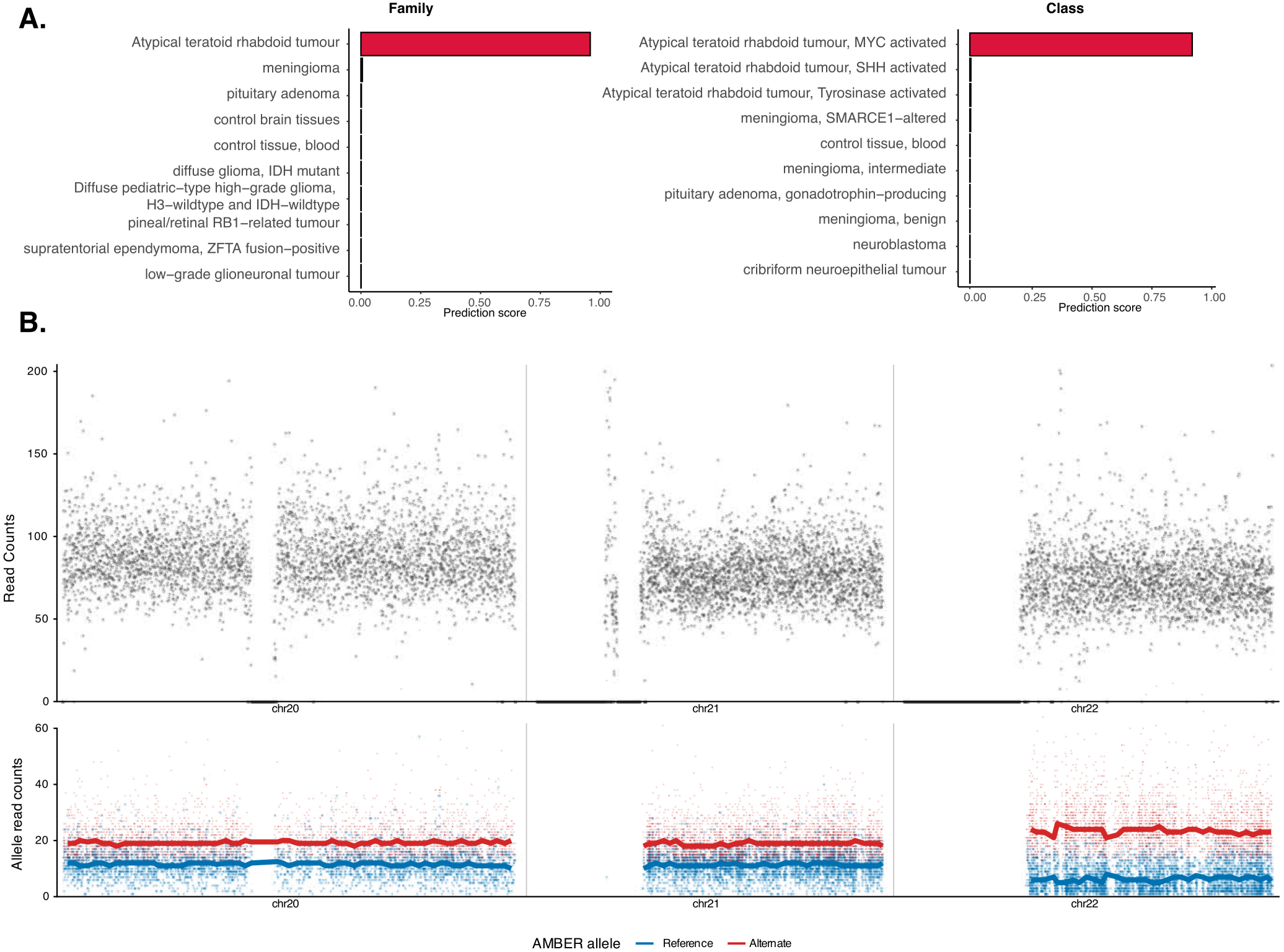
Example of diagnostic utility of NYU COMPASS assay even in low TF setting 5%: A teenager with disseminated leptomeningeal disease and no primary tumor mass to biopsy presented. Differential diagnosis included DLGNT (Diffuse leptomeningeal glioneuronal tumor). A: cfDNA DNA methylation analysis classified the tumor as atypical teratoid rhabdoid tumor (ATRT) MYC activated subtype, and exceedingly rare diagnosis in this age category with this presentation. Top scores shown. B: copy number analysis identified losss of heterozygosity (cnLOH) on Chr 22, typical for these tumors.

